# Spatial spread of the Ebola Bundibugyo Virus Disease epidemic in the Democratic Republic of the Congo: a gravity-kernel metapopulation modelling analysis

**DOI:** 10.64898/2026.11.27.26369138

**Authors:** Jacques L. Tamuzi, Laetitia D. Luyindula

## Abstract

**Background:** Predicting where an Ebola epidemic will spread next requires models that link case reports to geospatial data. We analysed the 2026 outbreak in the Democratic Republic of the Congo (DRC) at the level of health zones and provinces, and built a mobility-based forecasting framework that reports every estimate. This study aims to model the Ebola Bundibugyo virus (BDBV) transmissibility in spatial spread and over time and quantify the strength and scale of spatial clustering estimates.

**Methods:** We cleaned a situation-report database from 14 May to17 November 2026, linked to 519 health zones shapefile of DRC and population projections. We estimated the BDBV reproduction numbers, using renewal-equation and growth-rate methods, global and local Moran’s I, and fitted an invasion-hazard model in which the probability that an unaffected zone reports its first case depends on gravity-weighted incidence elsewhere, and an additive negative-binomial count model with local persistence and inflow terms. Models were fitted by maximum likelihood and adaptive Markov chain Monte Carlo (MCMC), combined in a stochastic metapopulation simulation, and validated by rolling-origin prediction and a hindcast.

**Results:** By 17 November 2026, 11,613 cases and 5,678 deaths with crude case-fatality 48.9%, 95% CI 48.0–49.8 had been reported from 67 of 519 health zones in 8 of 26 provinces; Ituri (68% of cases) and Nord-Kivu (26%) dominated. Incidence has plateaued at roughly 440–510 cases per week; the latest Cori R_t_ was 1.06 (95% CrI 0.97–1.15). Cases were strongly spatially clustered (Moran’s I = 0.82, 95% CI 0.73–0.91). Of 54 health zones affected by BDBV after the initial cluster, 70% were adjacent to an already-affected health zone with a median jump of 44 km. The best invasion model had a distance-decay exponent of 1.93 (95% CI 1.67–2.19; 95% CrI 1.69–2.21) and a spatial hazard declining by about 72% per 10 weeks (κ = −1.29; 95% CI −1.80 to −0.81), whereas receiving-zone population carried no detectable effect. One-week-ahead discrimination was good (AUC 0.89, 95% CI 0.82–0.95) and calibration in the large was adequate with 0.93, 95% CI 0.60–1.39. We forecast 1.4 newly affected health zones within 4 weeks (95% CI 0.4–3.0; 95% CrI 0.6–2.6) and 2.8 within 8 weeks (95% CI 0.8–6.0; 95% CrI 1.1–6.3), concentrated in health zones adjoining the active core, including Kamango, Jiba, Linga, Karisimbi, and Rethy. In a hindcast analysis, national weekly incidence was inside the 95% prediction interval in 7 of 7 weeks but the median under-predicted the observed plateau by 30–57%.

**Conclusions:** Spread of BDBV epidemic has been predominantly local and distance-limited, and the rate of geographic expansion has slowed even as within-zone transmission persists near the threshold. Mobility-based invasion models can rank health zones by risk with useful discrimination. Geospatial Forecasting should support the field surveillance in health zones adjacent to the active core.

## 1. Introduction

Ebola virus disease disseminates via networks of intimate contact, including the care of the ill, hazardous burials, and transmission within healthcare settings; thus, the geographical distribution of an outbreak is influenced by the movement of individuals and, consequently, infections within communities. Analyses of the 2014–2016 West African epidemic showed that its spatial expansion was structured by population size and distance, with long-distance jumps seeding new foci that then grew locally [1–5]. In the Democratic Republic of the Congo (DRC), the current outbreak with Bundibugyo virus (BDBV) demonstrated that insecurity, population displacement, violence against healthcare workers, shortages of personal protective equipment, limited health infrastructure, lack of trust in the government, and misinformation can sustain transmission despite sizeable response operations [6–8]. Comparatively to Zaire virus that has both a licensed vaccine and two approved targeted treatments, making it the only Ebola species with approved medical countermeasures, BDBV does not have any approved vaccine and treatments, resulting in high mortality and care limits. The ongoing BDBV epidemic was declared a public health emergency of international concern by the World Health Organization (WHO) and has already reached over 11,500 confirmed cases and 5,600 deaths [9]. The high-level transmission in the DRC calls for continued need for readiness in the region, including cross-border surveillance, points of entry monitoring, timely case detection and coordinated preparedness and response measures [9]. Six months into the outbreak of BDBV in the DRC , the response has expanded significantly, but further scale up is needed, with rising insecurity remaining the greatest obstacle to the expansion of operations [9].

Mobility-based metapopulation models are the standard way to turn such structure into forecasts. Gravity and radiation models describe flows between locations as increasing with population and decaying with distance, and have been used to explain and predict the spread of influenza, malaria and other pathogens [10–14]. In an unfolding outbreak such as the current BDBV in DRC, measured mobility data are rarely available at the spatial resolution of health zones. A pragmatic alternative is to infer the effective mobility kernel from the epidemic itself, by asking how the probability that a zone reports its first case depends on the incidence and distance of zones already affected. Complementary spatio-temporal count models, such as the epidemic framework, describe counts as a mixture of baseline, within-area persistence and inflow from other areas could be useful in the mobility-based metapopulation of BDBV [15,16]. In fact, Mobility-based metapopulation model using spatial analysis may play a substantial role to forecast high risk health of BDBV in DRC. The Flow Monitoring module records the volume, direction, and internal movements at key transit points [17]. Studies have shown that the low effective distance to DRC quantifies a critical vulnerability [14,17] defined effective distance as a measure that accounts for traffic volume along network paths, demonstrating that epidemics spread along effective distance rather than geographic distance [17]. A value of 0.18 indicates that the DRC provinces are effectively adjacent to multiple Ugandan districts, meaning the virus can reach Kampala within a few transmission-mobility steps [17]. WHO assesses the risk as very high in the Democratic Republic of the Congo as the country has substantial population connectivity but low response capacity [18].

Currently, The BDBV outbreak operational decisions are based pre-position surveillance, laboratory capacity, contact-tracing teams, disease surveillance, laboratory testing, infection prevention and control, clinical care, community engagement, research, logistics and support for response interventions and essential health services, engaging donors and mobilizing additional resources to address critical funding gaps and sustain response operations across affected and at-risk areas [19]. The is a gap in the literature that could forecast which currently unaffected health zones are most likely to report cases next, and how confident that ranks. We therefore aimed to: (i) describe the outbreak by health zone and province; (ii) estimate its transmissibility over time; (iii) quantify the strength and scale of spatial clustering; (iv) estimate an effective mobility kernel from the pattern of health zone invasions; (v) combine invasion and within-zone dynamics in a stochastic metapopulation forecast of newly affected health zones and weekly incidence; and (vi) evaluate how well this approach would have predicted what actually occurred.

## 2. Methods

### 2.1 Data sources

Three data sets were analysed including (1) A situation-report database in long format (9,863 rows: 183 national, 994 province and 8,686 health-zone rows) covering 14 May to 17 November 2026 and recording cumulative BDBV cases and deaths, daily new cases and, where available, contact-tracing, laboratory and treatment-centre indicators, (2) A health-zone population projection covering all 519 health zones (117.8 million inhabitants), and (3) a DRC polygon shapefile of the 519 health zones.

### 2.2 Data cleaning and construction of the analysis panel

The health-zone code was the join key between the population table and the DRC shapefile. Case-database names were normalised and matched to the population table. In zone rows, daily BDBV cases equalled the day-to-day change in cumulative cases exactly, so negative values represent re-attributions rather than noise. Such rows were flagged, not deleted: 55 zone rows showed a cumulative decrease, including a ‘harmonisation’ on 30–31 October that moved about 400 cases between health zones and ‘catch-up’ batches on 22 and 30 July (386 and 244 cases). Weeks were defined Monday–Sunday from 18 May 2026; the final week (16–22 November) contains two days of data and was never used for fitting. Weekly zone BDBV incidence was the change in cumulative count at week end. Because the harmonisation week only reallocated cases among health zones, its zone-level increments were replaced by the national increment distributed according to each health zone’s share of BDBV incidence in the adjacent weeks; four residual negative weekly changes were set to zero. Five unreported national days were filled by linear interpolation of the cumulative curve. Thirteen zones were already affected in the first health zone-level report and form the initial cluster. Geometry was handled in an equal-area projection centred on the DRC. Centroids and areas were computed per health zone, great-circle distances between centroids were calculated, and queen contiguity was determined by shared polygon vertices.

### 2.3 Descriptive epidemiology and reproduction number

Attack rates per 100,000 were given with exact Poisson 95% CIs [20] and Gamma-posterior 95% CrIs. Crude case-fatality ratios were given with Wilson 95% CIs and Jeffreys beta 95% CrIs [21]. Differences in zone-level BDBV attack rates between provinces with at least three affected zones were tested with the Kruskal–Wallis test (effect size ε^2^ with bootstrap 95% CI) and Holm-adjusted Mann–Whitney comparisons, with group medians summarised by bootstrap 95% CIs [22] and Bayesian-bootstrap 95% CrIs [23]. Association between zone population and cumulative BDBV cases used Spearman’s ρ with a Bonett–Wright 95% CI and a Bayesian-bootstrap 95% CrI. The time-varying reproduction number R_t_ was estimated nationally from daily BDBV incidence with the renewal-equation method of Cori *et al*. [24] (7-day trailing window; Gamma prior with mean 5 and SD 5), which yields posterior medians and 95% CrIs. As a frequentist counterpart we fitted a negative-binomial log-linear model to the last 14 days to obtain the growth rate *r* with a Wald 95% CI and converted it to R using R = (1 + *r*θ)^k^ for a gamma-distributed serial interval with shape *k* and scale θ [25]. The serial interval was assumed to be gamma-distributed with mean 15.3 days and SD 9.3 days, taken from the West African epidemic [2]; no outbreak-specific estimate was available.

### 2.4 Spatial autocorrelation

Global Moran’s I [26] was computed for log_10_(1 + cumulative attack rate per 100,000) across all 519 zones (zero for unaffected zones) using row-standardised queen contiguity, six-nearest-neighbour and inverse-distance (<300 km) weights. Inference used 999 permutations for the pseudo *p*-value, a delete-one-zone jackknife for the 95% CI of *I*, and — as an approximate Bayesian counterpart — the Student-*t* posterior of the slope of the Moran scatterplot under a flat prior, which treats zones as independent and is therefore reported for completeness only. Local indicators of spatial association (LISA) [27] were estimated with 999 conditional permutations and Benjamini–Hochberg false-discovery-rate control [28]. Weekly Moran’s I of incidence rate was computed for each complete week. For every zone invaded after the initial cluster we computed the distance to the nearest health zone affected in an earlier week, namely the ‘jump distance’, and whether the two health zones were adjacent.

### 2.5 Invasion-hazard model with a gravity kernel

Time was discretised in weeks. For every zone *j* not yet affected at the start of week *t*, the probability of reporting a first case during that week was modelled as

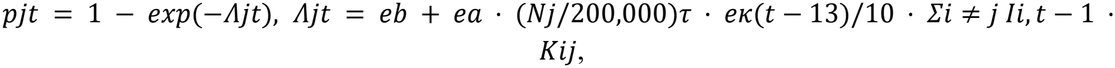

where *I*_i,t−1_ is the number of cases in zone *i* in the previous week, *N*_j_ the population of health zone *j, b* a background (unlinked) introduction hazard, τ a population elasticity of the receiving health zone, κ a time trend of the spatial term and *K*_ij_ the mobility kernel. Six models were compared: M0, constant hazard; M1, population only; M2, adjacency kernel (queen contiguity); M3, gravity kernel *K*_ij_ = (*d*_ij_/200 km)^−ρ^; M4, gravity kernel multiplied by exp(θ·same province); and M5, the gravity kernel with the time trend κ. Because no measured mobility data were available, ρ, τ, θ and κ are identified from the epidemic itself. The 13 health zones of the initial cluster define the initial condition; 54 later first-report events were modelled over 11,727 at-risk health zone-weeks.

### 2.6 Spatio-temporal count model

For zones affected in the previous week, weekly cases were modelled as negative-binomial with the additive mean *µit* = *νi* + *λt* · *Yi, t* − 1 + *φt* · *Σj* ≠ *i WijYj, t* − 1, where ν_i_ is a province-specific baseline, λ_t_ = exp(β_0_ + β_1_·trend) the local persistence multiplier, *φt* = *exp*(*γ*0 + *γ*1 · *trend*) the inflow multiplier and *W*_ij_ column-normalised weights (so that each source zone’s cases are shared among receivers). Three variants were compared, mainly C0 meaning no inflow, C1 meaning adjacency weights, and C2 meaning gravity weights, with ρ fixed at its M5 maximum-likelihood value. The additive form was adopted after a log-linear specification was found to predict well one week ahead but to decay spuriously when simulated forward. A population term on the baseline was tested and dropped (ΔAIC = +2).

### 2.7 Statistical inference

Each model was fitted twice. Firstly frequentist analysis using a multi-start limited-memory Broyden–Fletcher–Goldfarb–Shanno (L-BFGS-B) maximum likelihood, with Wald 95% CIs for the count model and profile-likelihood 95% CIs [29] for the invasion models were used as the maximum-likelihood background hazard lay on its lower bound where Wald intervals are invalid. Secondly, a Bayesian analysis using weakly informative priors (invasion model: *b, a* ∼ N(−6, 3^2^); τ ∼ N(0.5, 1); ρ ∼ N(1.5, 1) truncated to 0.05–8; θ ∼ N(0, 1.5^2^); κ ∼ N(0, 1); count model: normal priors on log-scale parameters, sampled with an adaptive random-walk Metropolis algorithm [30], four chains of 12,000 iterations (invasion) or 6,000 iterations (count) with the first half discarded. Convergence was assessed with split R-hat [31] (maximum 1.007 for the invasion models and 1.023 for the count models) and effective sample size (minimum 889 and 364, respectively). Models were compared by Akaike Information Criterion (AIC) and by Widely Applicable Information Criterion (WAIC) [32].

### 2.8 Stochastic metapopulation forecast

The forecast combined the selected invasion model (M5) and count model (C2). Starting from the state at the end of the last complete week (week 26, ending 15 November 2026), each simulated week (i) unaffected health zones were invaded with the model-implied probability, (ii) affected health zones generated negative-binomial counts, and (iii) a newly invaded health zone received a first-week count resampled from the 54 observed first-week counts (median 1). Trend terms were frozen at the last observed week, and simulated health zone-week counts were capped at three times the largest observed value. Zone-level probabilities used a Rao-Blackwellised estimator, meaning the sum of simulated weekly hazards, which removes most Monte-Carlo noise.

Parameter uncertainty was propagated in two parallel ways with eight stochastic replicates per parameter set as Bayesian analysis with 300 draws from the joint posteriors, giving 95% CrIs; and **frequentist** analysis using 200 cluster-bootstrap refits [22] in which receiving zones (invasion model) and affected health zones (count model) were resampled with replacement and the models re-estimated by maximum likelihood, giving 95% CIs. Forecasts were made for 1, 2, 4, and 8 weeks ahead. Province-level outputs were obtained by aggregating health zone-level simulations.

### 2.9 Validation

About Rolling-origin validation, origins at weeks 9–25 (invasion models; 17 one-week-ahead predictions) and 13–25 (count models), models were refitted on data up to the origin and used to predict the following week. Invasion models were scored by area under the ROC curve (AUC), Brier score, mean logarithmic score and the ratio of observed to expected events; count models by the mean logarithmic score and mean absolute error [33]. Uncertainty was obtained by resampling origin weeks. Hindcast was explained by the whole pipeline that was re-run using only data up to the week ending 27 September 2026 (week 19), simulating weeks 20–26, and compared with observed new health zones and weekly incidence.

## 3. Results

### 3.1 Description of the outbreak

Between 14 May and 17 November 2026, 11,613 cases and 5,678 deaths were reported (crude case-fatality ratio 48.9%, 95% CI 48.0–49.8; 95% CrI 48.0–49.8), corresponding to an attack rate of 9.9 per 100,000 (95% CI 9.7–10.0). Cases were reported from 67 of the 519 health zones, located in 8 of 26 provinces **(Table 1**). Ituri accounted for 7,946 cases (68.4%; 172.7 per 100,000, 95% CI 168.9–176.6) and Nord-Kivu for 2,996 (25.8%); the largest zone totals were Bunia (2,116 cases; 897 per 100,000), Rwampara (1,238; 1,049 per 100,000), Beni (935), Nizi (887) and Mongbalu (740). Crude case-fatality varied from 32.1% in Tshopo (95% CI 24.1–41.4) to 55.2% in Nord-Kivu (95% CI 53.4–57.0); crude values are right-censored and are lower bounds.

**Table 1.** Cases, deaths, attack rate and crude case-fatality ratio by province, to 17 November 2026.

| **Province** | **Zones affected / total** | **Cases** | **Deaths** | **Attack rate per 100,000 (95% CI \| 95% CrI)** | **Crude CFR, % (95% CI \| 95% CrI)** |
|---|---|---|---|---|---|
| DRC (all provinces) | 67/519 | 11,613 | 5,678 | 9.9 (9.7–10.0 \| 9.7–10.0) | 48.9 (48.0–49.8 \| 48.0–49.8) |
| Ituri | 28/36 | 7,946 | 3,751 | 172.7 (168.9–176.6 \| 169.0–176.6) | 47.2 (46.1–48.3 \| 46.1–48.3) |
| Nord-Kivu | 17/34 | 2,996 | 1,654 | 32.2 (31.0–33.3 \| 31.0–33.3) | 55.2 (53.4–57.0 \| 53.4–57.0) |
| Haut-Uele | 8/13 | 534 | 231 | 22.7 (20.8–24.7 \| 20.9–24.7) | 43.3 (39.1–47.5 \| 39.1–47.5) |
| Tshopo | 7/23 | 109 | 35 | 3.7 (3.0–4.4 \| 3.0–4.4) | 32.1 (24.1–41.4 \| 23.9–41.3) |
| Bas-Uele | 3/11 | 13 | 4 | 0.91 (0.5–1.5 \| 0.5–1.5) | 30.8 (12.7–57.6 \| 11.4–57.7) |
| Nord-Ubangi | 2/11 | 10 | 1 | 0.58 (0.3–1.1 \| 0.3–1.0) | 10.0 (1.8–40.4 \| 1.1–38.1) |
| Sud-Kivu | 1/34 | 3 | 1 | 0.04 (0.0–0.1 \| 0.0–0.1) | 33.3 (6.1–79.2 \| 3.9–82.3) |
| Sud-Ubangi | 1/16 | 2 | 1 | 0.06 (0.0–0.2 \| 0.0–0.2) | 50.0 (9.5–90.5 \| 6.1–93.9) |

Note: CI: exact Poisson (attack rate) or Wilson (CFR); CrI: Gamma posterior. CFR = deaths ÷ cases to date (right-censored).

Weekly incidence peaked at 857 cases in the week of 20 July — a week that included a batch of 386 backlog cases reported on 22 July — and then settled into a plateau: over the last twelve complete weeks it ranged between 383 and 586 cases per week, and was 442 in the last complete week (9–15 November; **Figure 1**). Zone-level attack rates differed between the five provinces with at least three affected health zones (Kruskal–Wallis χ^2^_4_ = 14.4, *p* = 0.006; ε^2^ = 0.23, 95% CI 0.11–0.45). Median zone attack rates were 89 per 100,000 in Ituri (95% CrI 16–193), 44 in Nord-Kivu, 21 in Haut-Uélé, 6 in Tshopo and 3 in Bas-Uélé; the only pairwise contrast with Holm-adjusted *p* < 0.10 was Ituri versus Bas-Uélé (*p* = 0.071). Cumulative cases in a health zone were not related to its population (Spearman ρ = 0.03, 95% CI −0.21 to 0.27; 95% CrI −0.21 to 0.27; *n* = 67).

**Figure 1.**
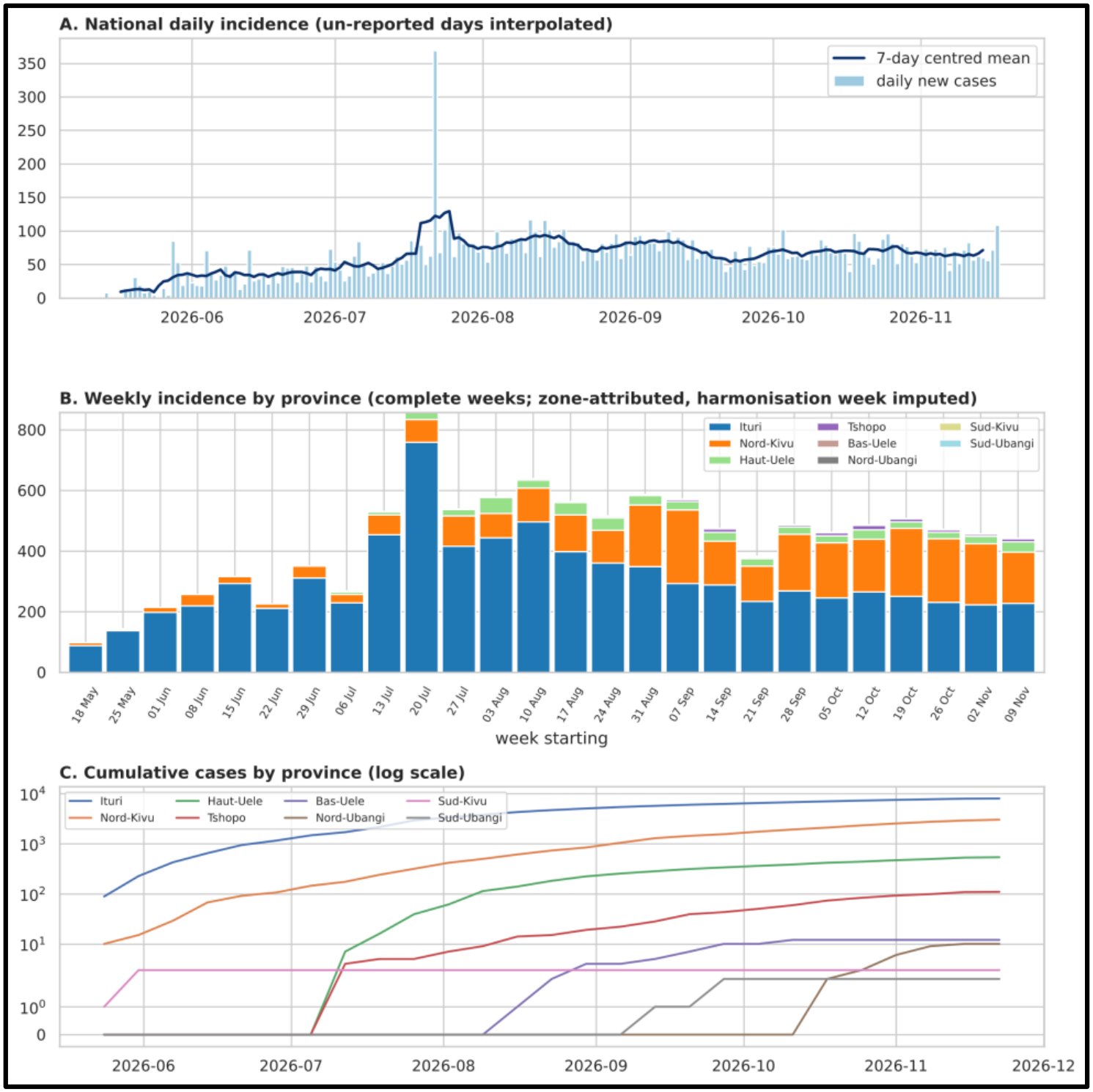
Epidemic curves. (A) National daily incidence with 7-day centred mean (five unreported days interpolated). (B) Weekly incidence by province for complete weeks (zone-attributed; the harmonisation week is imputed). (C) Cumulative cases by province (logarithmic scale).

### 3.2 Transmissibility

The Cori estimate of R_t_ was 3.62 on 4 June (95% CrI 3.19–4.10), fell to 1.18 on 24 June (1.04–1.33), rose to 2.38 on 24 July (2.22–2.55) — coinciding with the catch-up reports — and from September hovered close to 1: 0.94 (0.87–1.03) on 2 September, 0.92 (0.84–1.01) on 2 October, 0.98 (0.89–1.07) on 3 November and 1.06 (0.97–1.15) on 17 November (**Figure 2**). The growth-rate method gave a wider but consistent frequentist interval at the last date (R = 1.26, 95% CI 0.84–1.80). Both intervals include 1, so the data are compatible with a stable plateau rather than a clear decline or resurgence.

**Figure 2.**
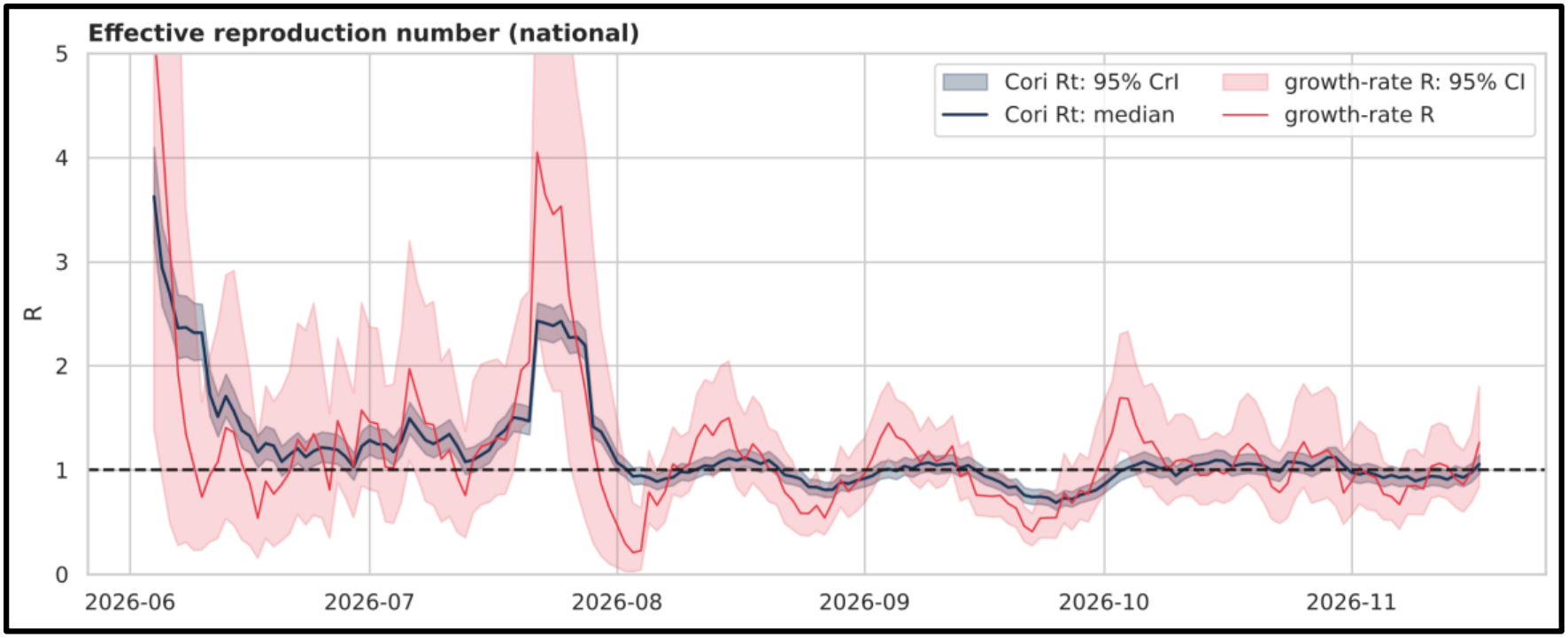
Effective reproduction number, national. Blue: Cori median with 95% credible interval (7-day window). Red: growth-rate estimate with 95% confidence interval (14-day window).

### 3.3 Spatial pattern

Attack rates were strongly clustered in space (**Figures 3 and 4**). Global Moran’s I was 0.817 with queen weights (permutation *p* = 0.001; jackknife 95% CI 0.728–0.906; approximate 95% CrI 0.785–0.850), 0.849 with six-nearest-neighbour weights (95% CI 0.769–0.929; 95% CrI 0.812–0.887) and 0.646 with inverse-distance weights (95% CrI 0.610–0.683); all lay far outside the 95% permutation null ranges (at most ±0.06). Weekly Moran’s I of incidence rate had a median of 0.61 (range 0.38–0.69) and was significant (*p* < 0.05) in all 25 weeks examined, so clustering has been a persistent rather than a transient feature. LISA identified 41 high–high health zones (FDR *q* < 0.05) forming one contiguous cluster across Ituri, Nord-Kivu and Haut-Uélé, two high–low and five low–high outliers, and 108 low–low health zones that simply mark areas without cases.

**Figure 3.**
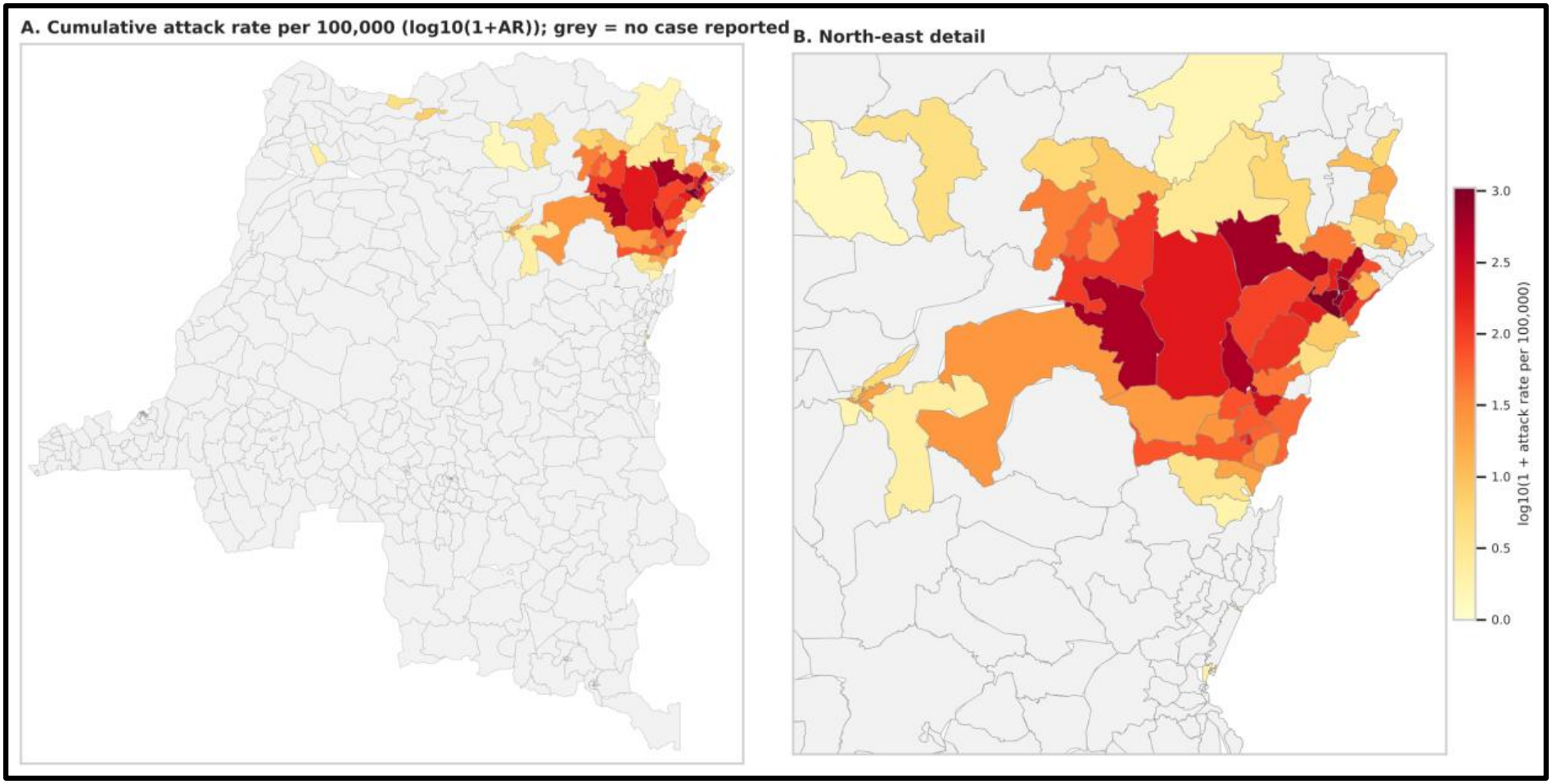
Cumulative attack rate per 100,000 (log10(1 + rate)) by health zone; grey = no case reported. (B) North-eastern detail.

**Figure 4.**
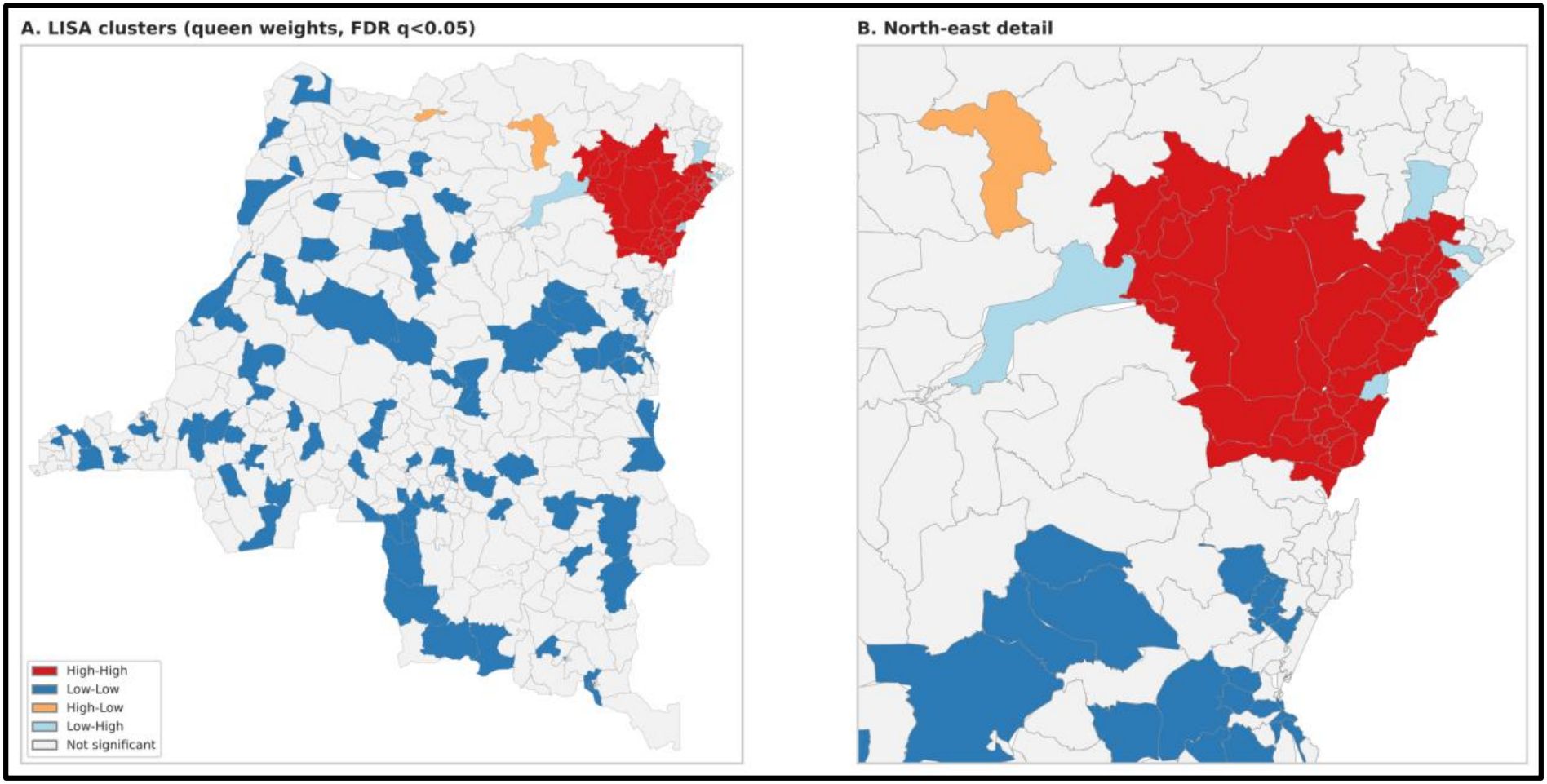
Local Moran (LISA) clusters, queen weights, false-discovery-rate q < 0.05. High–high: high attack rate surrounded by high-rate zones. Low–low patches denote zones with no cases.

Fifty-four health zones were invaded after the initial cluster. The median distance to the nearest health zone affected in an earlier week was 44 km (95% CI 34–60; 95% CrI 34–65; interquartile range 27–84 km), 70% (95% CI 57–81%) were adjacent to an already-affected zone, and ten jumps exceeded 100 km (maximum 553 km). Jumps were shorter in Ituri (median 36 km, *n* = 21) and Nord-Kivu (30 km, *n* = 12) than in Haut-Uélé (79 km, *n* = 8), Bas-Uélé (114 km, *n* = 3) and Tshopo (127 km, *n* = 7), i.e. expansion beyond the core occurred in longer steps.

### 3.4 Invasion-hazard models

Spatial structure improved fit decisively (**Table 2**). Relative to the constant-hazard model M0, the adjacency model M2 reduced AIC by 144 units and the gravity model M3 by 186; M3 outperformed M2 by 41.8 AIC units (ΔWAIC 43.3). Adding same-province coupling (M4) brought no gain (ΔAIC+0.7; θ = −0.64, 95% CI −1.73 to 0.47). Adding a time trend (M5) improved on M3 by a further 28.5 AIC units (ΔWAIC 28.6), and M5 was selected.

**Table 2.** Invasion-hazard models: in-sample comparison and one-week-ahead rolling-origin validation (weeks 9–25; 20 events).

| **Model** | **k** | **ΔAIC** | **ΔWAIC** | **AUC (95% CI \| 95% CrI)** | **Brier** | **Mean log score** | **Obs/exp events (95% CI \| 95% CrI)** |
|---|---|---|---|---|---|---|---|
| M0 constant hazard | 1 | 214.2 | 215.7 | 0.65 (0.56–0.73 \| 0.56–0.72) | 0.0026 | −0.0192 | 0.40 (0.27–0.52 \| 0.27–0.53) |
| M1 population only | 2 | 198.8 | 199.7 | 0.70 (0.60–0.79 \| 0.60–0.78) | 0.0026 | −0.0188 | 0.40 (0.27–0.53 \| 0.27–0.54) |
| M2 adjacency | 3 | 70.3 | 71.9 | 0.77 (0.66–0.87 \| 0.67–0.87) | 0.0030 | −0.0167 | 0.45 (0.32–0.58 \| 0.33–0.58) |
| M3 gravity | 4 | 28.5 | 28.6 | 0.91 (0.86–0.96 \| 0.85–0.95) | 0.0034 | −0.0171 | 0.38 (0.27–0.48 \| 0.28–0.49) |
| M4 gravity + same-province | 5 | 29.2 | 29.3 | 0.91 (0.85–0.95 \| 0.85–0.95) | 0.0034 | −0.0172 | 0.38 (0.27–0.49 \| 0.29–0.49) |
| M5 gravity + time trend | 5 | 0.0 | 0.0 | 0.89 (0.82–0.95 \| 0.82–0.94) | 0.0027 | −0.0152 | 0.93 (0.60–1.39 \| 0.58–1.34) |

Note: k = number of parameters. ΔAIC/ΔWAIC relative to the best model (M5). Intervals for validation metrics: multinomial resampling of origin weeks (CI) and Bayesian bootstrap over weeks (CrI).

In M5 (**Table 3**) the distance-decay exponent was ρ = 1.93 (profile 95% CI 1.67–2.19; posterior median 1.95, 95% CrI 1.69–2.21): doubling the distance between two health zones reduced the importation weight by about 74% (**Figure 5**). The spatial hazard declined over the outbreak, κ = −1.29 per 10 weeks (95% CI −1.80 to −0.81; 95% CrI −1.73 to −0.79), a reduction of about 72% per 10 weeks. Receiving-health zone population had no detectable effect (τ = −0.27, 95% CI −0.81 to 0.28; 95% CrI −0.71 to 0.34). The background hazard of unlinked introductions was not identified: its maximum-likelihood value lay at the lower bound, the profile-likelihood upper limit was e^−7.69^ ≈ 4.6 × 10^−4^ per zone-week, and the Bayesian posterior (median −9.7 on the log scale) is partly prior-driven.

**Table 3.**
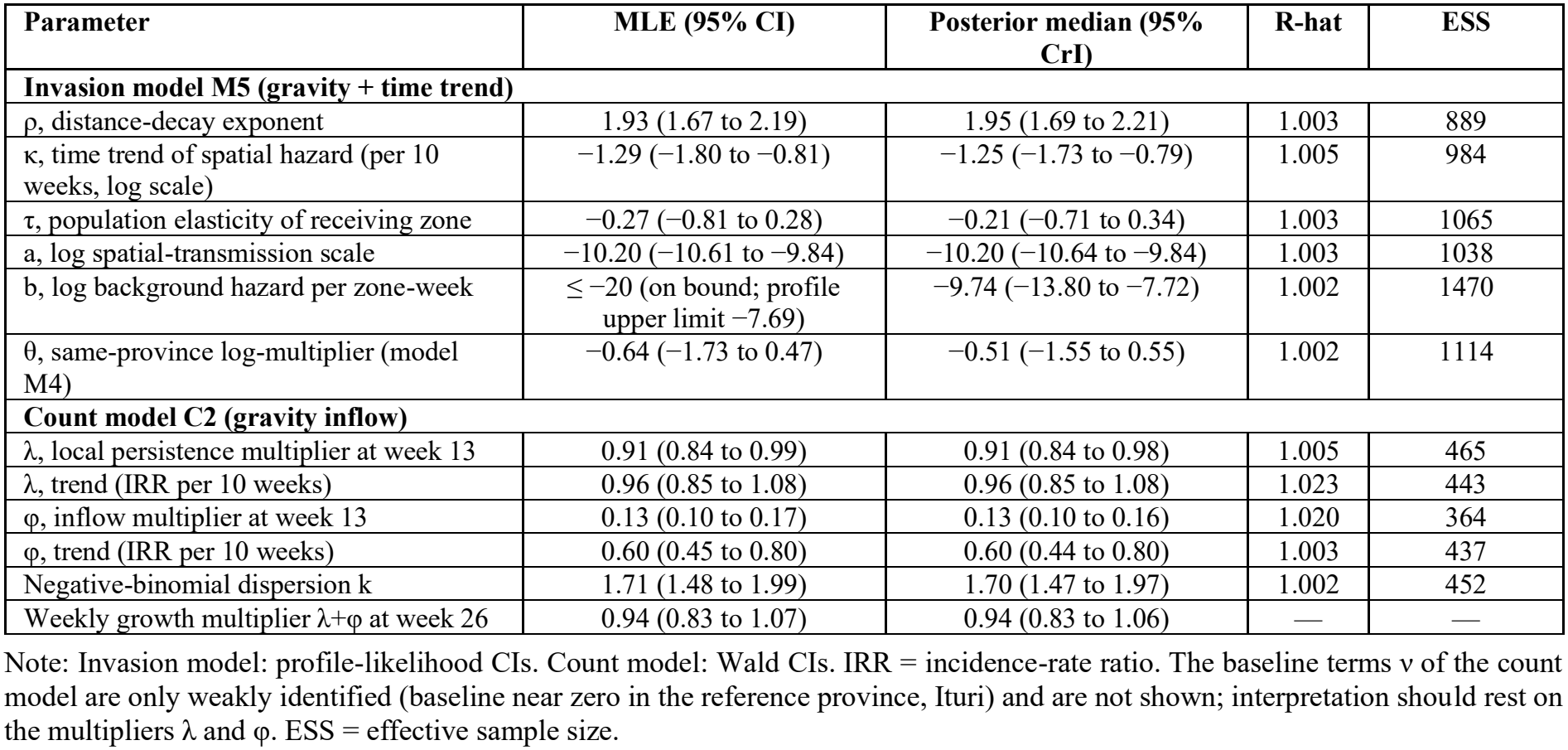
Parameter estimates of the selected invasion model (M5) and count model (C2): maximum likelihood with 95% CI and posterior median with 95% CrI.

**Figure 5.**
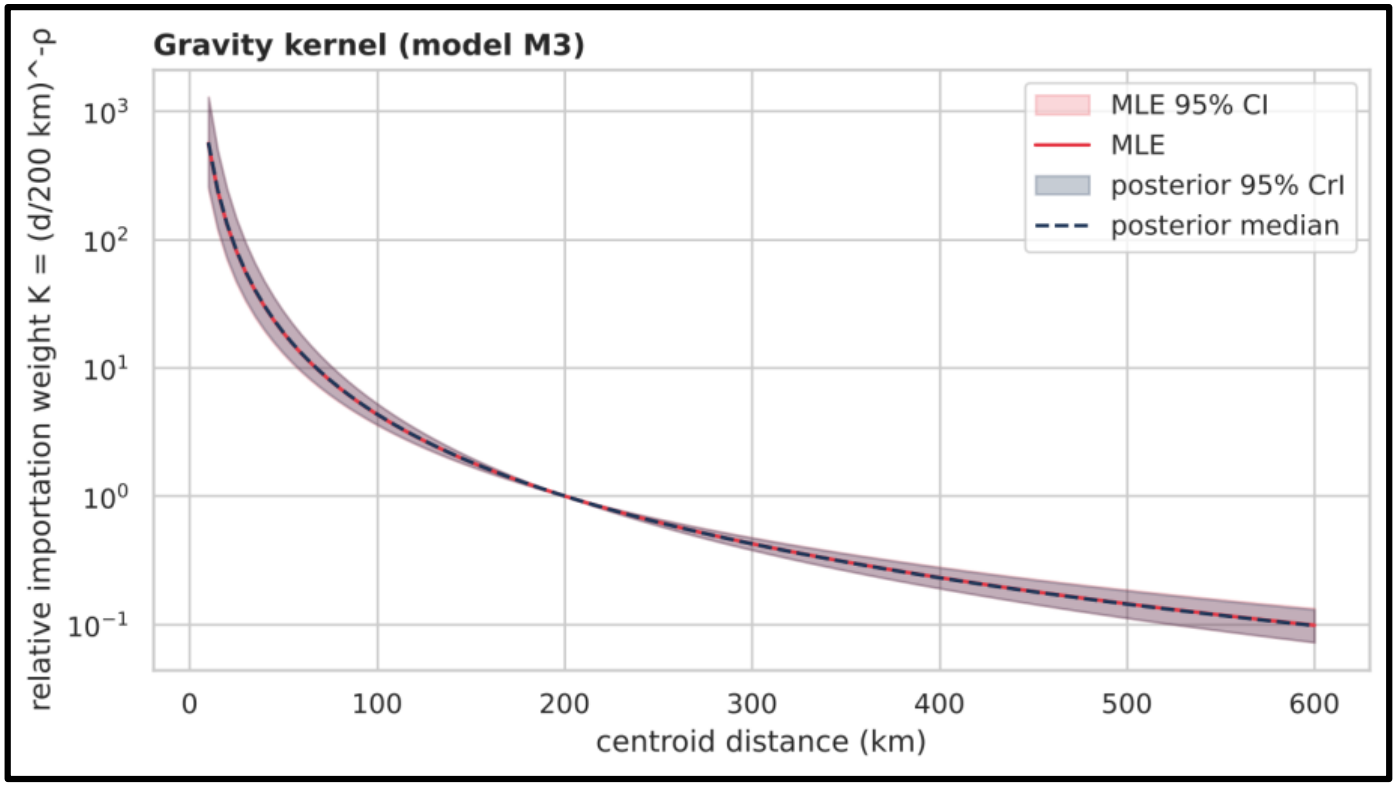
Estimated gravity kernel (model M3): relative importation weight (d/200 km)^−ρ^ versus centroid distance. Red: maximum likelihood with 95% CI; blue: posterior with 95% CrI.

### 3.5 Count model

Within affected health zones, adding inflow from other zones improved the model markedly **(Table 3**): relative to C0, AIC was lower by 62.9 units for adjacency weights (C1) and by 88.4 units for gravity weights (C2, which was also preferred over C1 by 25.5 units; ΔWAIC 87.1 versus C0). In rolling-origin validation, C2 improved the mean log score over C0 by 0.036 per prediction (95% CI 0.016–0.059; 95% CrI 0.017–0.058) and C1 by 0.027 (0.006–0.050; 0.008–0.052); mean absolute error was similar (3.36 versus 3.45 cases per health zone-week). In C2, each case in a zone produced an expected 0.91 cases in the same health zone the following week at week 13 (λ; 95% CI 0.84–0.99; 95% CrI 0.84– 0.98) and a further 0.13 cases via inflow (φ; 0.10–0.17; 0.10–0.16). The inflow multiplier declined over time (IRR 0.60 per 10 weeks; 95% CI 0.45–0.80; 95% CrI 0.44–0.80), whereas the trend in local persistence was small and uncertain (0.96; 0.85–1.08). The combined weekly growth multiplier within affected health zones at week 26 was 0.94 (95% CI 0.83–1.07; 95% CrI 0.83–1.06): compatible with a slow decline or with a steady state.

### 3.6 Forecast

Of 519 zones, 452 had not reported a case. The selected models imply 0.3 (week 1), 0.7 (week 2), 1.4 and 2.8 newly affected health zones expected within 1, 2, 4 and 8 weeks, respectively; the 4-week figure was 1.4 (bootstrap 95% CI 0.4–3.0; posterior 95% CrI 0.6–2.6) and the 8-week figure 2.8 (95% CI 0.8– 6.0; 95% CrI 1.1–6.3). Risk was concentrated in health zones adjoining the active core (**Table 4, Figure 6**): Kamango (Nord-Kivu; 27 km from Oicha) had the highest 4-week probability (0.14, 95% CrI 0.05– 0.30; bootstrap 0.17, 95% CI 0.05–0.41), followed by Jiba (0.09), Linga (0.07), Karisimbi (0.06) and Rethy (0.06). Bayesian and bootstrap intervals agreed closely, indicating that the ranking does not hinge on the priors.

**Table 4.** Ten unaffected health zones with the highest probability of a first report within 4 weeks (forecast origin 15 November 2026).

| **Zone (province)** | **Nearest affected zone (km)** | **P within 4 wk, Bayesian mean (95% CrI)** | **P within 4 wk, bootstrap mean (95% CI)** | **P within 8 wk, Bayesian mean (95% CrI)** | **P within 8 wk, bootstrap mean (95% CI)** |
|---|---|---|---|---|---|
| Kamango (Nord-Kivu) | Oicha (27) | 0.137 (0.047–0.296) | 0.166 (0.045–0.414) | 0.217 (0.069–0.478) | 0.250 (0.074–0.573) |
| Jiba (Ituri) | Fataki (21) | 0.087 (0.029–0.185) | 0.106 (0.029–0.254) | 0.152 (0.048–0.334) | 0.178 (0.044–0.449) |
| Linga (Ituri) | Fataki (25) | 0.065 (0.023–0.144) | 0.078 (0.020–0.202) | 0.115 (0.036–0.249) | 0.139 (0.034–0.350) |
| Karisimbi (Nord-Kivu) | Goma (3) | 0.061 (0.007–0.249) | 0.075 (0.004–0.282) | 0.176 (0.020–0.574) | 0.196 (0.011–0.675) |
| Rethy (Ituri) | Rimba (17) | 0.061 (0.020–0.133) | 0.073 (0.019–0.195) | 0.110 (0.033–0.239) | 0.130 (0.034–0.363) |
| Angumu (Ituri) | Logo (20) | 0.032 (0.011–0.068) | 0.037 (0.010–0.094) | 0.060 (0.020–0.143) | 0.069 (0.018–0.179) |
| Biringi (Ituri) | Aungba (35) | 0.026 (0.010–0.057) | 0.031 (0.008–0.080) | 0.049 (0.016–0.106) | 0.058 (0.016–0.144) |
| Nyarambe (Ituri) | Logo (24) | 0.023 (0.008–0.045) | 0.025 (0.007–0.065) | 0.043 (0.014–0.092) | 0.048 (0.013–0.132) |
| Makoro (Haut-Uele) | Watsa (44) | 0.021 (0.008–0.042) | 0.024 (0.007–0.056) | 0.037 (0.012–0.079) | 0.043 (0.012–0.103) |
| Binza (Nord-Kivu) | Kayna (53) | 0.019 (0.007–0.039) | 0.021 (0.006–0.052) | 0.036 (0.012–0.079) | 0.040 (0.012–0.097) |

Note: Probabilities are means over simulations; intervals are 2.5th–97.5th percentiles across posterior draws (CrI) or bootstrap refits (CI). The full list for all 452 unaffected zones is provided as supplementary data.

**Figure 6.**
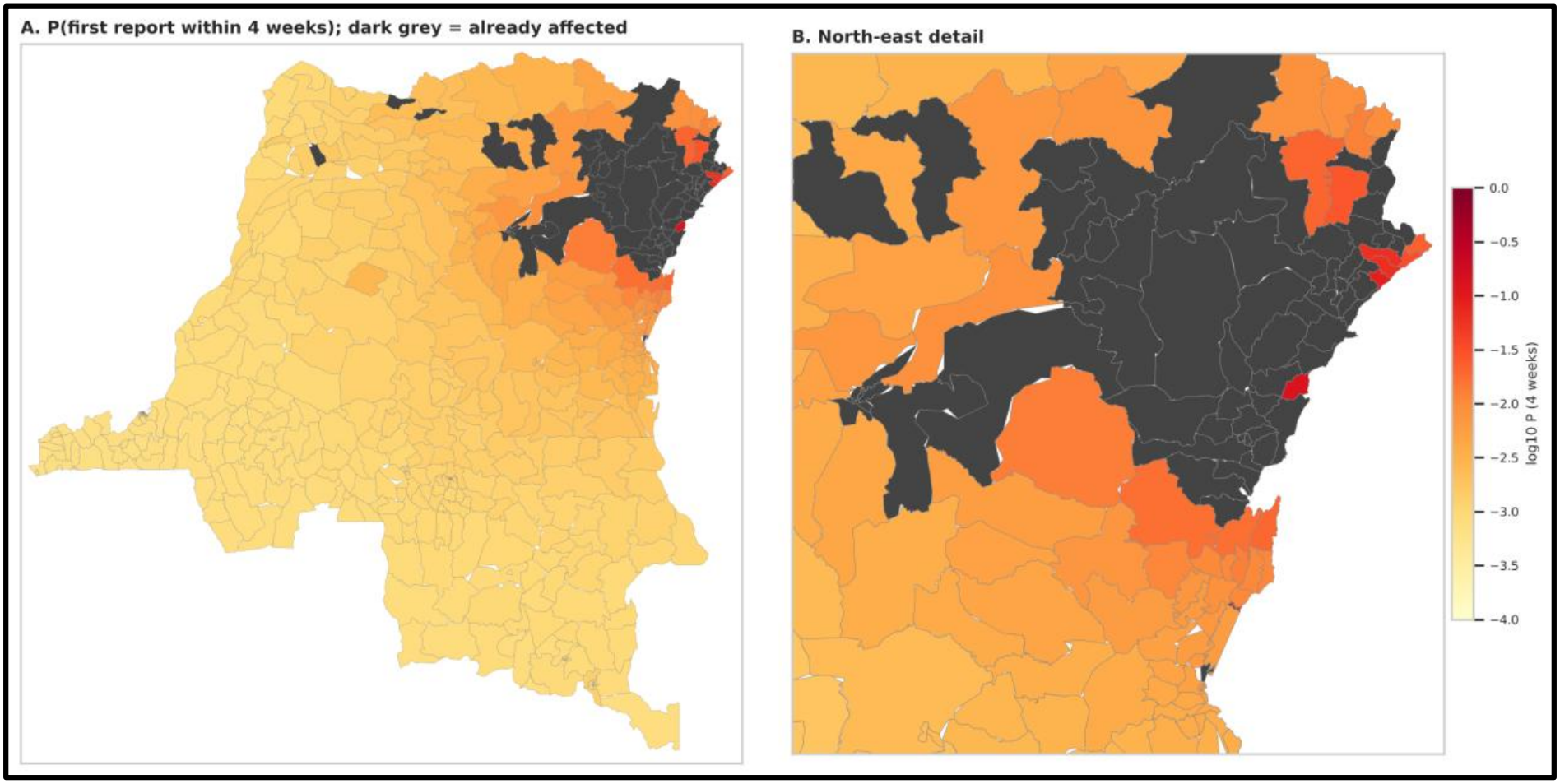
Probability that an unaffected health zone reports its first case within 4 weeks (log10 scale). Dark grey: already affected. (B) North-eastern detail.

At province level (**Table 5**), Nord-Kivu (probability of at least one new affected zone within 8 weeks 0.50; 95% CrI 0.21–0.82; 95% CI 0.21–0.91) and Ituri (0.42; 0.18–0.72; 0.17–0.84) were most likely to add zones, followed by Sud-Kivu, which has a single affected zone (0.24; 0.10–0.46; 0.08–0.56). For provinces without any case, estimated probabilities were low (for example Maniema 0.09, 95% CrI 0.03–0.17; 95% CI 0.02–0.18) but should be read as upper bounds: the data cannot identify the background hazard of unlinked introductions, so the Bayesian values for distant provinces (e.g. Kinshasa, CrI 0.01–0.26) are driven largely by the prior, whereas the bootstrap values (CI 0.00–0.13) reflect the data alone.

**Table 5.** Province outlook over 8 weeks: expected number of newly affected zones and probability of at least one.

| **Province** | **Zones affected now / total** | **Expected new zones in 8 wk (95% CrI \| 95% CI)** | **P(≥1 new zone in 8 wk) (95% CrI \| 95% CI)** |
|---|---|---|---|
| Nord-Kivu | 17/34 | 0.72 (0.23–1.52 \| 0.24–1.99) | 0.503 (0.210–0.816 \| 0.214–0.908) |
| Ituri | 28/36 | 0.57 (0.19–1.21 \| 0.19–1.67) | 0.421 (0.175–0.721 \| 0.172–0.843) |
| Sud-Kivu | 1/34 | 0.30 (0.11–0.68 \| 0.08–0.94) | 0.244 (0.100–0.460 \| 0.078–0.561) |
| Kinshasa | 0/35 | 0.21 (0.01–2.13 \| 0.00–0.29) | 0.065 (0.008–0.258 \| 0.004–0.132) |
| Tshopo | 7/23 | 0.14 (0.05–0.31 \| 0.04–0.40) | 0.129 (0.050–0.265 \| 0.041–0.329) |
| Haut-Uele | 8/13 | 0.09 (0.03–0.19 \| 0.03–0.24) | 0.088 (0.032–0.181 \| 0.028–0.216) |
| Maniema | 0/18 | 0.09 (0.03–0.18 \| 0.02–0.20) | 0.086 (0.032–0.167 \| 0.022–0.181) |
| Kasaï-Oriental | 0/19 | 0.06 (0.01–0.35 \| 0.01–0.36) | 0.044 (0.010–0.159 \| 0.006–0.135) |

Nationally, the simulations projected a gradual decline in weekly cases from a median of 414 (95% prediction interval 269–621) in the week beginning 16 November to 241 (77–923) in the week beginning 4 January 2027 (Bayesian; bootstrap 246, 76–913), with the interval widening to include a return to the present level (**Table 6, Figure 7**). Because these medians assume a continued decline and, as shown below, the same approach under-predicted the plateau in a hindcast, they should be read as a conservative scenario rather than a best guess.

**Table 6.** National weekly incidence forecast (zone-attributed cases) and cumulative number of newly affected zones.

| **Week beginning** | **Median cases (95% PI), Bayesian** | **Median cases (95% PI), bootstrap** | **Cumulative new zones, Bayesian mean (95% CrI)** | **Cumulative new zones, bootstrap mean (95% CI)** |
|---|---|---|---|---|
| 16 Nov 2026 | 414 (269–621) | 411 (270–647) | 0.3 (0.0–0.9) | 0.3 (0.0–1.0) |
| 23 Nov 2026 | 382 (211–747) | 378 (212–756) | 0.7 (0.0–1.5) | 0.6 (0.1–1.8) |
| 30 Nov 2026 | 351 (161–804) | 352 (173–838) | 1.0 (0.2–2.1) | 1.0 (0.1–2.5) |
| 07 Dec 2026 | 328 (138–847) | 324 (143–830) | 1.4 (0.4–2.9) | 1.3 (0.2–3.2) |
| 14 Dec 2026 | 294 (111–887) | 298 (118–846) | 1.7 (0.5–3.8) | 1.6 (0.4–4.0) |
| 21 Dec 2026 | 280 (100–870) | 280 (101–847) | 2.1 (0.6–4.5) | 1.9 (0.5–4.8) |
| 28 Dec 2026 | 259 (85–930) | 260 (88–911) | 2.5 (0.8–5.6) | 2.3 (0.5–5.8) |
| 04 Jan 2027 | 241 (77–923) | 246 (76–913) | 2.8 (0.9–6.8) | 2.6 (0.6–6.5) |

PI: prediction interval including parameter and process uncertainty (2.5th–97.5th percentile across all simulations). Cumulative new zones are counted from the end of week 26.

**Figure 7.**
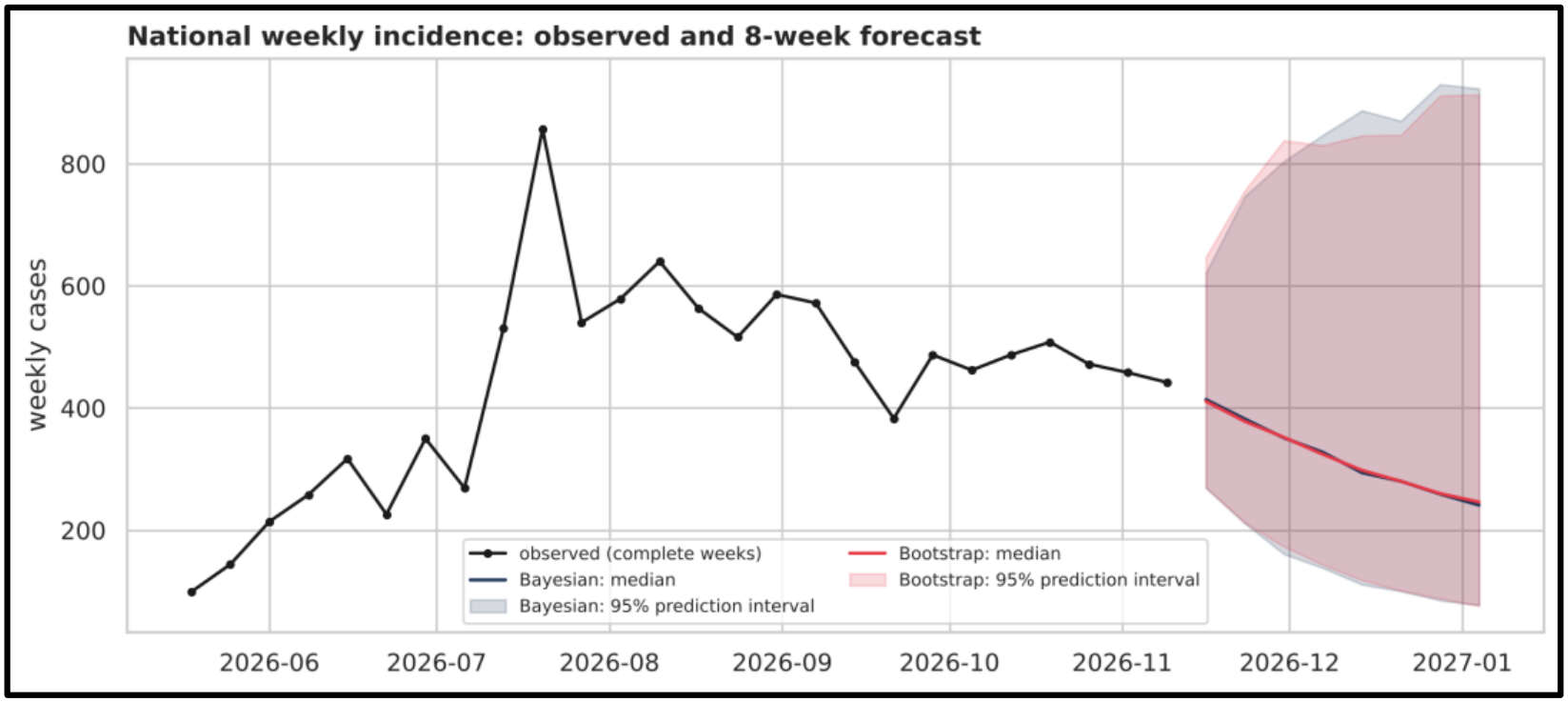
Observed weekly incidence and 8-week forecast. Lines: median; bands: 95% prediction intervals (blue: Bayesian posterior draws; red: bootstrap refits).

### 3.7 Validation

In Rolling-origin, the gravity-based invasion models discriminated well between health zones that were and were not invaded in the following week (**Table 2**): AUC 0.91 for M3 (95% CI 0.86–0.96; 95% CrI 0.85–0.95) and 0.89 for M5 (95% CI 0.82–0.95; 95% CrI 0.82–0.94), compared with 0.77 for adjacency (0.66–0.87; 0.67–0.87), 0.70 for population alone and 0.65 for the constant hazard. Models without a trend over-predicted events by a factor of about 2.5 (observed/expected 0.38–0.45), whereas M5 was well calibrated in the large (0.93; 95% CI 0.60–1.39; 95% CrI 0.58–1.34) and had the best log score (−0.0152; 95% CI −0.0194 to −0.0110). The Brier score of M5 (0.0027; 95% CI 0.0018–0.0037) was no better than that of a constant base rate (0.0026), i.e. useful ranking but little gain in absolute probability accuracy given only 20 events. M5 was introduced after this calibration problem became apparent in the same data, so these scores are optimistic with respect to model selection.

In Hindcast, using only data up to the week ending 27 September 2026 (week 19), the pipeline expected 3.6 newly affected zones in weeks 20–26 (95% simulation interval 0–10) and four were observed; AUC for the cumulative probability of invasion was 0.83 and the Brier score (0.0088) equalled that of the base rate (0.0087). Observed weekly incidence lay within the 95% prediction interval in 7 of 7 weeks, but the predicted median was 30–57% below the observed value and the gap widened over time (**Table 7**), because the model extrapolated the decline estimated from the early weeks while incidence in fact plateaued.

**Table 7.** Hindcast from the week ending 27 September 2026: observed versus predicted weekly incidence.

| **Week beginning** | **Observed cases** | **Predicted median (95% PI)** | **Median vs observed** | **Observed inside 95% PI** |
|---|---|---|---|---|
| 28 Sep 2026 | 487 | 341 (217–522) | −30% | yes |
| 05 Oct 2026 | 462 | 305 (162–583) | −34% | yes |
| 12 Oct 2026 | 487 | 274 (127–638) | −44% | yes |
| 19 Oct 2026 | 508 | 248 (101–683) | −51% | yes |
| 26 Oct 2026 | 472 | 223 (79–688) | −53% | yes |
| 02 Nov 2026 | 458 | 210 (63–643) | −54% | yes |
| 09 Nov 2026 | 442 | 190 (56–625) | −57% | yes |

## 4. Discussion

This analysis suggests that the geospatial spread of the BDBV outbreak has been predominantly local. Seventy per cent of newly affected health zones were adjacent to a zone already affected, the median jump was 44 km, and the fitted gravity kernel decays steeply with distance (exponent ≈ 1.9). Clustering was strong and persistent in every week examined, and the spatial hazard declined markedly over the outbreak, even though within-zone transmission remained close to the epidemic threshold: R_t_ has hovered around 1 since September and weekly incidence has been on a plateau of roughly 440 to 510 cases. In other words, the outbreak appears to be geospatially slowing while remaining entrenched in the core of Ituri and Nord-Kivu. This could be explained by effective surveillance and response. In fact, WHO also highlighted a community alert program called “Taximoto” in Ituri that speeds up identification and reporting of suspected cases [34]. Another plausible explanation is that, after months of intense BDBV transmission, the pool of susceptible individuals in affected communities becomes depleted. In addition, communities may adopt protective behaviours, such as safe burial practices and reduced physical contact, which further limit spread.

Two features of the estimated mobility kernel deserve discussion. First, the population of the receiving zone had no detectable effect (τ 95% CI −0.81 to 0.28), in contrast with the usual gravity assumption [10,11]. With only 54 invasion events, and affected zones being fairly homogeneous in size, this may reflect low power; it may also indicate that proximity to active transmission, rather than size, determines risk in this setting. Second, expansion beyond the core occurred in longer jumps in Haut-Uélé, Bas-Uélé and Tshopo (median 79–127 km), which could reflect travel corridors or reporting delays as shown in different studies [18,35].

The most consistent findings of this geospatial forecasting is a short list of health zones adjoining the active core, including Kamango, Jiba, Linga, Karisimbi, and Rethy, where probabilities of reporting a first BDBV case within four weeks are several-fold higher than elsewhere in DRC, roughly 6–14% each, versus under 2% for 98% of the 452 unaffected zones. Together with the province-level outlook, this supports prioritising enhanced surveillance, laboratory access and contact-tracing capacity, and, where appropriate in these health zones and their neighbours. The expected number of new health zones over two months was estimated at three, which implies that surveillance is more valuable as a targeted than as a blanket tool. At the same time, the model assigns very little probability to distant provinces; because the background hazard is not identified from these data, that should not be read as evidence of safety, and routine alert management should continue everywhere in DRC.

This is the first study using mobility-based metapopulation and geospatial models to forecast high risk BDBV in DRC. This study has multiple strengths, including large-count quantities (attack rates, case-fatality) the two coincide; for the invasion and forecast quantities they also agree closely, which indicates that conclusions are not an artefact of the priors. Where they diverge, the background hazard and the risk for distant provinces correctly flags weak identification. The study also illustrates two modelling pitfalls. A log-linear count model with logarithmic persistence terms predicted well one step ahead but decayed spuriously when simulated forward, because multiplicative overdispersed noise combined with a concave transformation does not preserve the mean (‘volatility drag’); the additive, style formulation preserves the mean and is the safer basis for multi-week simulation [15,16]. And a time-constant invasion hazard over-predicted new zones by a factor of about 2.5 once spread had slowed; allowing the spatial term to decline restored calibration. This study also includes multiple limitations, mainly the fact that no measured mobility data were included and, the kernel summarises where cases followed cases, not observed travel, and is confounded by surveillance intensity, access and response activities. Furthermore, zone-level reporting began on 21 May and was incomplete until about mid-July and ‘initial cluster’ zones may include zones affected earlier. The 30–31 October harmonisation required imputation for one week, and the catch-up batches in July inflate incidence and R_t_ in that period. Only 54 zones were invaded after the initial cluster and the validation set contains 20 events, so validation intervals were wide. The time-trend invasion model (M5) and the additive count model were adopted after diagnostics on the same data; the validation is therefore optimistic about model selection. Other limitations such as level bias in the incidence forecast. In the hindcast, the median under-predicted observed incidence by 30–57%, although all prediction intervals covered the data. The national median trajectory should be interpreted as a conservative scenario; forecasts of new zones were better calibrated than forecasts of case counts. Furthermore, the risk of unlinked introductions to distant provinces cannot be estimated from these data; Bayesian estimates for those provinces are prior-influenced. Lastly, limitations related to assumptions such as the serial interval was borrowed from the West African epidemic; crude case-fatality is right-censored; forecasts assume unchanged control measures with trends frozen at the last observation; the Moran’s I credible interval is only approximate because it ignores spatial dependence. Future priorities include incorporating measured mobility (mobile-phone, market, river and road data) and security and access covariates, linking cases through contact-tracing and genomic data to replace the inferred kernel with observed transmission links, allowing time-varying and zone-specific reproduction numbers, including the effect of vaccination coverage, prospective evaluation, updating forecasts weekly and scoring them against subsequent reports, and a spatial scan statistic for formal space-time cluster detection.

## 5. Conclusion

The BDBV outbreak in the DRC has so far expanded mainly into neighbouring health zones, at a rate that has slowed markedly, while within-zone transmission has plateaued near the epidemic threshold in Ituri and Nord-Kivu. A gravity-kernel metapopulation model estimated from surveillance data alone ranks unaffected health zones by risk with good discrimination and identifies a short list of zones adjoining the active core as most likely to report cases in the next one to two months, with Bayesian and frequentist intervals in close agreement. The same analysis shows the limits of such forecasts: probabilities are poorly resolved at the low end, risk for distant areas is not identifiable without mobility data, and the level of future incidence is more uncertain than its direction. Used as one input among several, and updated weekly, this framework can help target surveillance and response to the health zones where they are most likely to matter.

## Data Availability

All data are available from Ebola-tracker data portal (https://ebola-tracker.org/en/database), population data from the UN Population Division (https://population.un.org/dataportal/), and DRC shapefile from GADM data (https://gadm.org/download_country.html).

## 6. Declarations

### Author Contributions

Conception : Jacques L Tamuzi.

Data collection : Jacques L Tamuzi.

Data curation: Jacques L Tamuzi and Laetitia D Luyindula.

Data analysis: Jacques L Tamuzi.

Writing first draft: Jacques L Tamuzi and Laetitia D Luyindula.

Editing and reviewing: Jacques L Tamuzi and Laetitia D Luyindula.

### Data availability

All data are available from Ebola-tracker data portal (https://ebola-tracker.org/en/database), population data from the UN Population Division (https://population.un.org/dataportal/), and DRC shapefile from GADM data (https://gadm.org/download_country.html). Cleaned data included zone master table, zone-by-week panel, province and national series, distance matrix, adjacency list and zone-level forecasts.

### Ethical approval

Not applicable; the study used publicly available aggregated data. Aggregated surveillance counts without personal identifiers were analysed.

### Use of AI assistance

Analysis code were firstly conceived by the authors and an AI system (Claude, Anthropic) assisted to correct errors.

## References

1. Chowell, G.; Nishiura, H. Transmission Dynamics and Control of Ebola Virus Disease (EVD): A Review. BMC medicine 2014, 12, 196.

2. Team, W.E.R. Ebola Virus Disease in West Africa—the First 9 Months of the Epidemic and Forward Projections. New England Journal of Medicine 2014, 371, 1481–1495.

3. Kramer, A.M.; Pulliam, J.T.; Alexander, L.W.; Park, A.W.; Rohani, P.; Drake, J.M. Spatial Spread of the West Africa Ebola Epidemic. Royal Society open science 2016, 3, 160294.

4. Merler, S.; Ajelli, M.; Fumanelli, L.; Gomes, M.F.; y Piontti, A.P.; Rossi, L.; Chao, D.L.; Longini, I.M.; Halloran, M.E.; Vespignani, A. Spatiotemporal Spread of the 2014 Outbreak of Ebola Virus Disease in Liberia and the Effectiveness of Non-Pharmaceutical Interventions: A Computational Modelling Analysis. The Lancet Infectious Diseases 2015, 15, 204–211.

5. CDC Ebola Outbreak: Current Situation; 2026;

6. Ilunga Kalenga, O.; Moeti, M.; Sparrow, A.; Nguyen, V.-K.; Lucey, D.; Ghebreyesus, T.A. The Ongoing Ebola Epidemic in the Democratic Republic of Congo, 2018–2019. New England Journal of Medicine 2019, 381, 373–383.

7. Wannier, S.R.; Worden, L.; Hoff, N.A.; Amezcua, E.; Selo, B.; Sinai, C.; Mossoko, M.; Njoloko, B.; Okitolonda-Wemakoy, E.; Mbala-Kingebeni, P. Estimating the Impact of Violent Events on Transmission in Ebola Virus Disease Outbreak, Democratic Republic of the Congo, 2018–2019. Epidemics 2019, 28, 100353.

8. Henao-Restrepo, A.M.; Camacho, A.; Longini, I.M.; Watson, C.H.; Edmunds, W.J.; Egger, M.; Carroll, M.W.; Dean, N.E.; Diatta, I.; Doumbia, M. Efficacy and Effectiveness of an rVSV-Vectored Vaccine in Preventing Ebola Virus Disease: Final Results from the Guinea Ring Vaccination, Open-Label, Cluster-Randomised Trial (Ebola Ça Suffit!). The Lancet 2017, 389, 505–518.

9. WHO Ebola Disease Caused by Bundibugyo Virus-Democratic Republic of the Congo, Kenya and Nigeria; 2026;

10. Balcan, D.; Colizza, V.; Gonçalves, B.; Hu, H.; Ramasco, J.J.; Vespignani, A. Multiscale Mobility Networks and the Spatial Spreading of Infectious Diseases. Proceedings of the national academy of sciences 2009, 106, 21484–21489.

11. Viboud, C.; Bjørnstad, O.N.; Smith, D.L.; Simonsen, L.; Miller, M.A.; Grenfell, B.T. Synchrony, Waves, and Spatial Hierarchies in the Spread of Influenza. science 2006, 312, 447–451.

12. Simini, F.; González, M.C.; Maritan, A.; Barabási, A.-L. A Universal Model for Mobility and Migration Patterns. Nature 2012, 484, 96–100.

13. Wesolowski, A.; Eagle, N.; Tatem, A.J.; Smith, D.L.; Noor, A.M.; Snow, R.W.; Buckee, C.O. Quantifying the Impact of Human Mobility on Malaria. Science 2012, 338, 267–270.

14. Brockmann, D.; Helbing, D. The Hidden Geometry of Complex, Network-Driven Contagion Phenomena. science 2013, 342, 1337–1342.

15. Held, L.; Höhle, M.; Hofmann, M. A Statistical Framework for the Analysis of Multivariate Infectious Disease Surveillance Counts. Statistical modelling 2005, 5, 187–199.

16. Meyer, S.; Held, L.; Höhle, M. Spatio-Temporal Analysis of Epidemic Phenomena Using the R Package Surveillance. Journal of Statistical Software 2017, 77, 1–55.

17. Walekhwa, A.W.; Mbaka, P.; Nannyonga, B.K.; Silal, S.P.; Bbuye, M.; Nakiire, L.; Lamorde, M.; Suilamon, T.A.; Kwesiga, B.; Sabiiti, W.; et al. Network-Based Modelling of Bundibugyo Ebola Virus Disease Importation and Spread in Uganda Using Displacement Tracking Matrix Flow Data and Non-Pharmaceutical Intervention Compliance Scenarios. medRxiv 2026, 2026.06.22.26356210, doi:10.64898/2026.06.22.26356210.

18. WHO Ebola Disease Caused by Bundibugyo Virus – Democratic Republic of the Congo, Kenya and Nigeria, 20 November 2026; 2026;

19. WHO Ebola Disease Caused by Bundibugyo Virus - Democratic Republic of the Congo; 2026;

20. Garwood, F. Fiducial Limits for the Poisson Distribution. Biometrika 1936, 28, 437–442.

21. Brown, L.D.; Cai, T.T.; DasGupta, A. Interval Estimation for a Binomial Proportion. Statistical science 2001, 101–117.

22. Efron, B. Bootstrap Methods: Another Look at the Jackknife. In Breakthroughs in statistics: Methodology and distribution; Springer, 1992; pp. 569–593.

23. Rubin, D.B. The Bayesian Bootstrap. The annals of statistics 1981, 130–134.

24. Cori, A.; Ferguson, N.M.; Fraser, C.; Cauchemez, S. A New Framework and Software to Estimate Time-Varying Reproduction Numbers during Epidemics. American journal of epidemiology 2013, 178, 1505–1512.

25. Wallinga, J.; Lipsitch, M. How Generation Intervals Shape the Relationship between Growth Rates and Reproductive Numbers. Proceedings of the Royal Society B: Biological Sciences 2007, 274, 599–604.

26. Moran, P.A. Notes on Continuous Stochastic Phenomena. Biometrika 1950, 37, 17–23.

27. Anselin, L. Local Indicators of Spatial Association—LISA. Geographical analysis 1995, 27, 93–115.

28. Benjamini, Y.; Hochberg, Y. Controlling the False Discovery Rate: A Practical and Powerful Approach to Multiple Testing. Journal of the Royal statistical society: series B (Methodological) 1995, 57, 289–300.

29. Venzon, D.J.; Moolgavkar, S.H. A Method for Computing Profile‐likelihood‐based Confidence Intervals. Journal of the Royal Statistical Society: Series C (Applied Statistics) 1988, 37, 87–94.

30. Haario, H.; Saksman, E.; Tamminen, J. An Adaptive Metropolis Algorithm. 2001.

31. Gelman, A.; Rubin, D.B. Inference from Iterative Simulation Using Multiple Sequences. Statistical science 1992, 7, 457–472.

32. Vehtari, A.; Gelman, A.; Gabry, J. Practical Bayesian Model Evaluation Using Leave-One-out Cross-Validation and WAIC. Statistics and computing 2017, 27, 1413–1432.

33. Gneiting, T.; Raftery, A.E. Strictly Proper Scoring Rules, Prediction, and Estimation. Journal of the American statistical Association 2007, 102, 359–378.

34. Elaine Ruth Fletcher Ebola Outbreak Shows Signs of Containment in Northeastern DRC – Still Expanding Elsewhere; 2026;

35. Kambale Kahingi, J.; Bebedi Nkamba, B.; Belanga Bola, J.; Mbokolo Bolima, C.; Ilonga Mpeti, E.; Mbanda Mpunza, C.; Bekoka Wanga, H.; Mpembe Ngila, R.; Belito Nyimi, J.; Shotsha Asamboa, L.; et al. When Detecting Ebola Is Not Enough: Closing the Response Interval in DRC. Nat Med 2026, doi:10.1038/s41591-026-04698-8.

